# Stacked ABR Wave I Amplitude and Speech-in-Noise Performance in Relation to Noise Exposure in Young Adults with Normal Hearing

**DOI:** 10.64898/2026.12.11.26369551

**Authors:** Nilesh J Washnik, Kelsey Mankel, Alexander Sergeev, Chandan Suresh, Rafael E Delagado, Li Xu, Ishan Sunilkumar Bhatt

## Abstract

**Introduction:** Empirical investigations on noise induced cochlear synaptopathy (NICS) in humans with high noise exposure background (NEB) have produced inconclusive results. A plausible explanation may be the insufficient sensitivity of current test protocols to detect NICS-related pathophysiology. Consequently, more sensitive and reliable diagnostic methods are warranted to identify NICS in humans.

**Methods:** In 34 college students with heterogeneous recreational noise exposure, NEB was quantified with an annual noise exposure questionnaire. ABRs were recorded from the left ear with tiptrode and mastoid electrodes using iChirp stimuli presented in quiet and with notched noise centered at one of five frequencies (0.5, 1, 2, 4, or 8 kHz) in separate conditions. Responses were aligned by wave I latency and summed to generate stacked ABR (SABR) waveforms. Click ABRs and speech recognition in noise (CNC words and AzBio sentences) were also measured. Linear mixed-effects models were adjusted for sex and measures of cochlear function.

**Results:** The association between NEB and wave I amplitude differed between stimuli (NEB × stimulus). Higher NEB was associated with smaller SABR wave I amplitude, but not click ABR wave I amplitude. Higher NEB was also associated with poorer CNC word recognition in noise, but not AzBio sentence recognition.

**Conclusion:** SABR wave I amplitude may be a candidate measure of noise-related neural change, but these preliminary findings require replication in larger samples and diverse age groups.

## 1. Introduction

Studies in animal models have shown that noise exposure inducing a substantial temporary threshold shift (TTS) - assessed 24 hours post-exposure - can result in the degeneration of synaptic connections between auditory nerve terminals and inner hair cells despite full recovery of hearing thresholds, a phenomenon termed cochlear synaptopathy (Furman et al., 2013; Kujawa and Liberman, 2009; Lin et al., 2011; Valero et al., 2017). Animal model studies have shown that different types of fibers are affected in cochlear synaptopathy. In a study on guinea pigs, Furman et al. (2013) reported a selective loss of low- and medium-spontaneous-rate (SR) auditory nerve fibers, whose proportion among sampled fibers at high characteristic frequencies fell from 47% in control ears to 29% in noise-exposed ears. In contrast, Suthakar and Liberman (2021) found in mice that both low- and high-spontaneous-rate fibers were affected in mice with cochlear synaptopathy, along with a paradoxical gain of function in the surviving fibers. The different fiber types affected, as reported by these two studies, may indicate varied perceptual consequences across species. Findings in one species cannot be assumed to apply to humans. The fibers with high thresholds and low spontaneous rate play a crucial role in encoding auditory signals in noisy environments, thereby facilitating speech perception under challenging listening conditions (Silkes and Geisler, 1991). The resultant loss of synaptic connections and auditory nerve fibers following TTS is designated as noise-induced cochlear synaptopathy (NICS) (Kujawa and Liberman, 2009) also known as noise-induced hidden hearing loss (NIHHL) (Shi et al., 2016), given its evasion of detection by standard audiometric threshold assessments.

Objective hallmarks of NICS across various animal species have consistently included a marked reduction in the amplitude of auditory brainstem response (ABR) wave I at moderate-to-high stimulus levels, indicative of cochlear neural degeneration (Furman et al., 2013; Kujawa and Liberman, 2009; Lin et al., 2011; Valero et al., 2017). In human cohorts, however, the utility of click-evoked ABR wave I amplitude as a diagnostic biomarker for NICS remains equivocal. Some studies have reported altered ABR measures in individuals with normal audiograms and extensive noise-exposure histories, including altered wave I/V amplitude ratios (Grose et al., 2017) and reduced tone burst ABR wave I amplitudes identified via Bayesian modeling (Bramhall et al., 2017). However, other foundational reports of noise-related wave I reductions (Stamper and Johnson, 2015a) were later qualified by a correction because participant sex was neither controlled for nor reported (Stamper and Johnson, 2015b). In contrast, others have not replicated these findings in comparably exposed populations (Fulbright et al., 2017; Grinn et al., 2017; Valderrama et al., 2018; Yeend et al., 2017). Several of these studies recorded wave I with a tiptrode, an ear-canal electrode that typically yields larger wave I amplitudes than mastoid recordings (Bramhall et al., 2017; Fulbright et al., 2017b; Grinn et al., 2017; Liberman et al., 2016; Prendergast et al., 2017a; Valderrama et al., 2018), yet findings remained inconsistent, and a number reported null results. Electrode placement therefore does not by itself explain the discrepancies across studies.

It is also worth mentioning that these human studies differ in the type of noise exposure examined: some investigated NICS in populations with occupational or military noise exposure (Bramhall et al., 2017; Bramhall et al., 2021; Dhruvakumar et al., 2021), whereas others evaluated populations with recreational noise exposure (Fulbright et al., 2017; Grinn et al., 2017; Grose et al., 2017; Liberman et al., 2016; Prendergast et al., 2017a). Prendergast et al. (2017a), for example, measured click-evoked ABR wave I amplitude and FFRs in 126 young adults with normal hearing and a wide range of self-reported lifetime noise exposure. Exposure in that cohort was predominantly recreational, with a small occupational subgroup. They found no significant association between lifetime noise exposure and either click-evoked ABR wave I amplitude or FFR. Since electrophysiological measures in various studies have given inconclusive results, computational models have also been explored. In a recent study, researchers utilized a computational model to predict synapse counts from DPOAE and ABR wave I amplitudes and reported that synapse counts were weakly associated with speech-in-noise performance (Buran et al., 2022). In addition to electrophysiological measures, researchers have also employed behavioral speech-in-noise perception measures, to evaluate NICS. This approach relies on the assumption that the loss of the auditory nerve fibers and synaptic ribbons degrades suprathreshold encoding of speech, specifically in noisy settings. Some studies have reported both reduced ABR wave I amplitude and poorer speech-in-noise performance (Bhatt et al., 2022; Liberman et al., 2016), while other found no association between noise exposure history and speech-in-noise performance (Fulbright et al., 2017; Grinn et al., 2017; Grose et al., 2017; Yeend et al., 2017). The relationship between noise exposure and speech in noise could also stem from outer hair cell (OHC) dysfunction; such findings therefore cannot show that deafferentation is responsible. Therefore, a measure of deafferentation should be shown to be directly related to speech in noise after OHC function has been taken into account. Accordingly, in the present study we also related auditory electrophysiological measures of interest to speech-in-noise performance after adjusting for measures of OHC function.

Proposed factors contributing to the inconclusive findings in NICS studies in humans include differing susceptibility to noise-induced damage (Attanasio et al., 1999; Henderson et al., 1993), substantial variability in ABR wave I amplitude attributable to demographic variables such as age, sex, and cranial dimensions (Don et al., 1994; Mitchell et al., 1989), inconsistencies in noise exposure quantification methodologies (Washnik et al., 2020), species-specific variations in synaptopathy vulnerability (Valderrama et al., 2018a), and the limited sensitivity of extant electrophysiological assays for detecting NICS in humans (Suresh and Krishnan, 2020). Other physiological measures have also been proposed to identify cochlear synaptopathy in humans, including the SP/AP ratio (Liberman et al., 2016), wave V latency in noise (Mepani et al., 2021), and the middle ear muscle reflex (Valero et al., 2016), although evidence for each remains mixed. Because no single measure is established, further work is needed on measures that are sensitive to auditory nerve loss and on how these measures relate to each other.

Human studies of NICS have therefore been inconclusive: click-evoked wave I amplitude has shown inconsistent associations with noise exposure, and the other proposed measures have mixed support. The limited sensitivity of click-evoked wave I amplitude may be one reason, so a more sensitive measure of auditory nerve function is needed to test whether noise exposure affects the human auditory nerve and how this relates to speech-in-noise performance. In pursuit of a sensitive and reproducible phenotype for NICS, the present investigation evaluates the stacked ABR (SABR), an established but seldom-used paradigm (Don et al., 1997), as a candidate measure of noise-related differences in auditory nerve activity and examines its relationship with speech-in-noise performance in normal-hearing young adults with varying noise exposure.

The SABR is derived from frequency-specific ABRs, as originally described by Don et al. (1997). Conventionally, this approach employs a broadband click stimulus to elicit pan-cochlear activation, followed by partitioning of the response into discrete frequency bands via high-pass masking and subsequent difference wave computations (Don and Eggermont, 1978). Each frequency-specific ABR is temporally aligned based on its peak wave V latency to mitigate cochlear traveling wave delays. The aligned waveforms are then summed using μV-weighted averaging to yield the SABR. Relative to conventional click-evoked ABR, the SABR manifests augmented amplitude, enhanced stability, and superior temporal coherence owing to the compensatory alignment and summation of band-specific responses (Don and Eggermont, 1978). The present study modifies SABR acquisition by using iChirp™ stimuli, linear-model versions of the CE-Chirp used by the commercially available Intelligent Hearing Systems (IHS) Smart EP platform, with notched noise across the specified frequency range to generate frequency-specific ABRs analogous to traditional derived-band responses (Abdala and Folsom, 1995; Folsom and Wynne, 1986; Oates and Purdy, 2001). Although traditional SABR approaches align derived-band ABRs on peak V (as shown in **Fig. 1**), we constructed a stacked ABR using ABR peak I alignment - an innovative approach not previously reported in the NICS literature. Because wave I stems directly from the auditory nerve, the primary site of cochlear synapropathy, we hypothesize that a peak-I-aligned SABR wave I amplitude, may provide improved sensitivity to synaptopathy-related neural changes by reducing inter-band phase cancellation of wave-I activity relative to the traditional peak-V-aligned SABR.

**Figure 1.**
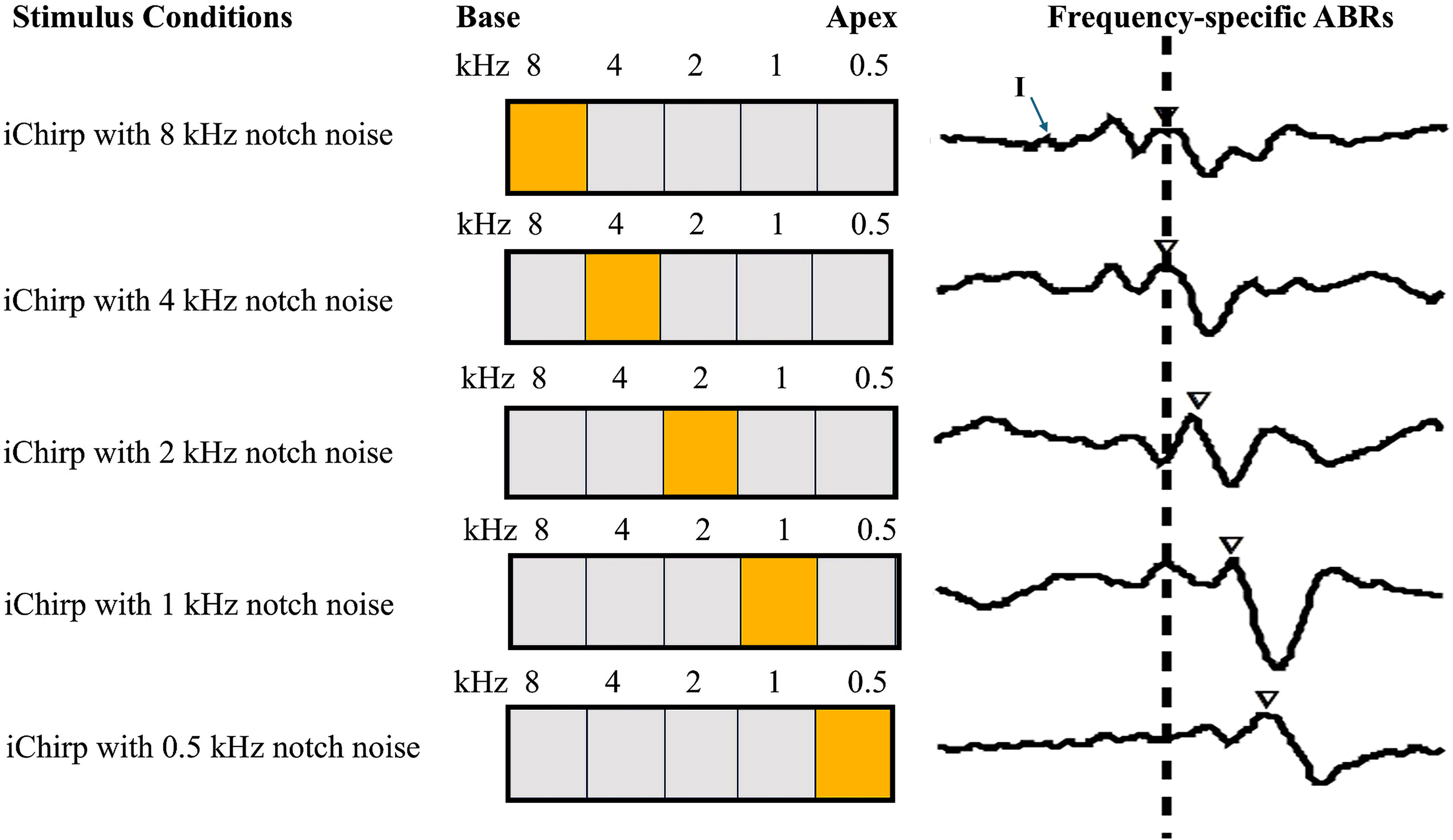
Schematic of the notched-noise iChirp conditions used to derive frequency-specific ABRs and of the conventional peak V-aligned stacked ABR. Each row shows one condition, in which the iChirp was presented with masking noise containing a notch centered at one of five frequencies (8, 4, 2, 1, or 0.5 kHz; one notch per condition). The orange segment marks the cochlear region (base to apex) left unmasked by the notch, and the grey segments mark the masked regions. The right column shows an example frequency-specific ABR for each condition; triangles mark wave V, and wave I is labeled in the top trace. Because responses from more apical regions arrive later, the peaks differ in latency. In the conventional approach, the responses are shifted so that wave V peaks align at the dashed vertical line and are then summed to generate the stacked ABR. In the present study, responses were instead aligned on wave I before summation.

The objectives of the current investigation were to (a) compare the stacked ABR and click ABR wave I amplitudes in their relationship with self-reported noise exposure, and (b) compare the associations of stacked and click ABR wave I amplitudes with word and sentence recognition in noise after accounting for sex and measures of cochlear function. We hypothesized that the stacked ABR wave I amplitude would show a stronger negative association with noise exposure than the click ABR wave I amplitude, and that it would show a stronger positive association with speech-in-noise performance than the click ABR wave I amplitude.

## 2. Methods

### 2.1. Participants

A cohort of 34 collegiate students (23 female, 11 male), aged 19 to 30 years (mean age =22.94 years, SD=2.80), was recruited. All the participants reported European ethnicity. Participants belonged to different majors such as Audiology, Speech Language Pathology, Physical Therapy, Exercise Physiology, Music, and Engineering. Inclusion criteria mandated no history of hearing, tinnitus, balance, or language impairments, nor any previous developmental, cognitive, neurological, or attention-related disorders. Participants were recruited via university-wide emails and campus flyers, with targeted outreach to student musicians and band members to enrich the sample with individuals possessing a significant noise exposure history (Kikidis et al., 2020; Suresh and Krishnan, 2022; Washnik et al., 2023, 2020). All participants were informed that data collection would occur across two sessions and were instructed to avoid exposure to loud sounds for at least 12 hours preceding each appointment. Compliance with this instruction was verbally confirmed immediately before testing; failure to comply resulted in rescheduling. Participants received a $30 gift card upon completion of the second session. This study received approval from the Institutional Review Board (IRB #21-X-86).

### 2.2. Procedures

The first session included collection of case history, administration of a noise-exposure questionnaire, routine audiological assessments (otoscopy, pure-tone audiometry, and tympanometry), extended high-frequency audiometry, the Consonant–Nucleus–Consonant (CNC) word test, and the AzBio sentence test. The second session consisted of Otoacoustic Emissions (OAE) and Auditory Brainstem Response (ABR) measurements. For all participants, the two sessions were completed within a 1–2-week interval. Each first session concluded with scheduling the appointment for the second session. Each session on average lasted for 1.5 hours.

#### 2.2.1. Participant Backgrounds and Noise Exposure Questionnaire

The first session started with obtaining informed consent followed by a detailed medical and auditory history interview. This interview included inquiries regarding general health, auditory function, history of head trauma, and balance issues. Participants then completed a validated noise exposure screening questionnaire, developed by Johnson et al. (2016), to quantify their noise exposure background (NEB). The questionnaire was structured in two parts. The first part evaluated non-music-related noise exposure over the past year, encompassing nine categories such as power tools, heavy machinery, firearms, aircraft, and amplified music via headphones or speakers. The second part consisted of nine questions specific to musical instrument use. Participants provided responses using a forced-choice format, rating the frequency and duration of exposure categorically to estimate the overall noise dose. The noise dose for each exposure category was calculated based on participant responses. Time spent in low-noise, routine activities was determined by subtracting the duration of high-noise activities from the annual total of 8,760 hours (365 days × 24 hours/day). The questionnaire data were used to compute activity-specific and cumulative noise doses, expressed as L_Aeq8760h_, where “L” denotes the sound pressure level in decibels (dB), “A” indicates A-weighted frequency response, “eq” signifies the equivalent continuous sound level over a specified period, and “8760h” represents the total annual exposure duration. The L_Aeq8760h_ was calculated using a 3-dB exchange rate to model the time-intensity relationship. Because the questionnaire covers only the previous 12 months, NEB reflects recent exposure and does not capture exposure earlier in life. Further details on the questionnaire methodology are available in Stamper and Johnson (2015) and Johnson et al. (2016).

#### 2.2.2. Otoscopy, Tympanometry, Pure Tone, and Extended High-Frequency Audiometry

Following the questionnaire, bilateral otoscopic examinations were conducted to ensure the integrity of the external ear canal and tympanic membrane. Middle ear function was evaluated using tympanometry (GSI 39; Grason-Stadler, Eden Prairie, MN, USA) with a 226 Hz probe tone and a pressure range of +400 to -400 daPa. All participants exhibited Type A tympanograms (static compliance ranging from 0.35 to 1.75 mL and pressure peak ranging from +50 to -100 daPa) in both ears, indicative of normal middle ear function. Hearing sensitivity was assessed in a sound-attenuated double-walled booth compliant with ANSI S3.1-1999 standards. Pure-tone air conduction thresholds were measured at octave and inter-octave frequencies from 0.25 to 8 kHz using an AVANT MedRx audiometer (Largo, FL, USA) with ER-3A insert earphones (Etymotic Research, Inc., Elk Grove Village, IL, USA). A pure-tone average (PTA346) was calculated for 3, 4, and 6 kHz, frequencies vulnerable to noise-induced hearing loss. Normal hearing was defined as thresholds ≤ 15 dB HL across 0.5 to 8 kHz. Extended high-frequency (EHF) thresholds were obtained at 10, 12.5, 14, and 16 kHz using Sennheiser HDA 200 circumaural earphones, with an EHF pure-tone average (PTAEHF) computed across 10, 12.5, and 14 kHz.

#### 2.2.3. CNC Test

After high-frequency audiometry, binaural speech recognition in noise was evaluated using the Consonant-Nucleus-Consonant (CNC) (House et al., 1965). The CNC test, assessing open-set monosyllabic word recognition, utilized a custom MATLAB program for stimulus delivery. The test comprises 10 lists, each containing 50 monosyllabic words. The CNC test administered in this study involved 250 words from five randomly drawn lists, presented in random order at 65 dB SPL in two-talker babble at signal-to-noise ratios (SNRs) of -9, -6, -3, 0, and +3 dB, with one 50-word list per condition. The same list was used for a given SNR for all participants, and only the order of the SNR conditions was randomized. The stimuli were presented through Sennheiser HD 280 circumaural headphones (Sennheiser, Wedemark, Germany). A practice session with three words (correct answer displayed post-response) preceded the main test. Participants typed their responses on an LCD monitor. Scoring included percentage correct for whole words (CNC-Word) and individual phonemes (CNC-Phoneme).

#### 2.2.4. AzBio Test

The AzBio test, which assesses sentence recognition in noise, was administered using the same MATLAB interface and headphones following a similar protocol as the CNC test. The test contains 33 lists, each comprising 20 sentences spoken by two male and two female talkers (Spahr et al., 2012). A practice trial consisting of three sentences preceded the main test, which included 100 sentences from five randomly drawn lists (lists 2, 3, 4, 5, and 10). The sentences were presented in a random order at 65 dB SPL in two-talker babble at the same SNRs previously listed (i.e., -9, -6, -3, 0, and +3 dB), with one 20-sentence list per SNR condition. Responses were scored as the percentage of correctly repeated words.

#### 2.2.5. DPOAE Test

The second experimental session commenced with the evaluation of outer hair cell function in the cochlea via Distortion Product Otoacoustic Emissions (DPOAE) testing. Measurements were conducted using a specialized auditory diagnostic system (Smart DPOAE, Intelligent Hearing Systems, Miami, FL, USA) interfaced with an ER-10D probe (Etymotic Research, Inc., Elk Grove Village, IL, USA). DPOAEs were recorded across a frequency range of 500 to 6000 Hz, with distortion products at 2F1-F2 calculated for F2 frequencies spanning the same range, sampled at three points per octave. Stimuli were presented at a level combination of 65/55 dB sound pressure level (SPL), maintaining a frequency ratio (F2/F1) of 1.22.

#### 2.2.6. Auditory Brainstem Response (ABR)

Following the DPOAE assessment, auditory evoked potential (AEP) testing was conducted in the same controlled environment as the initial session, using the IHS Duet diagnostic platform (Intelligent Hearing Systems, Miami, FL, USA). Auditory Brainstem Responses (ABRs) were recorded using a dual-channel electrode configuration, incorporating a left mastoid-placed electrode and a tiptrode positioned within the left ear canal using magnetically shielded insert earphones.ER-2 insert earphones (ER-2; Etymotic Research, Illinois, USA) with its relatively flat frequency response. Specifically, the inverting electrodes for channels 1 and 2 were placed at the left mastoid and ear canal, respectively, while the non-inverting electrode was positioned at the vertex (Cz) and the ground electrode at the lower forehead (Fpz). Prior to electrode placement, all four sites were prepared with an alcohol wipe and Nuprep skin prep gel to minimize inter-electrode impedance. Impedance values were maintained below 3 kΩ, with inter-electrode differences kept under 2 kΩ, and were continuously monitored throughout the session to ensure signal integrity.

Recording parameters for ABRs included a gain of 100,000 and bandpass filtering between 30 Hz and 3000 Hz. An artifact rejection threshold was set at 31 µV. ABRs were sampled at 40,000 Hz, with a temporal window of 12.8 ms encompassing pre- and post-stimulus intervals. Initial ABR recordings employed 100 µs click stimuli and broadband iChirp stimuli (duration: 3.95 ms), both delivered at 80 dB nHL with alternating polarity at a rate of 21.3 stimuli per second. Two sets of 2000 sweeps were acquired for both click- and iChirp-evoked ABRs. Subsequently, frequency-specific ABRs were elicited using broadband iChirp stimuli paired with notch noise at center frequencies of 500, 1000, 2000, 4000, and 8000 Hz, all presented at 80 dB nHL. The selection of these stimulus parameters was informed by spectral analyses of the iChirp and notched noise signals, confirming effective suppression of iChirp components outside the targeted notch frequency regions. The notched noise characteristics are shown in Table 1. Two replicates of 2000 sweeps were collected for each notched noise condition to ensure robust data acquisition.

**Table 1.** Notched noise characteristics.

| Notched Noise specifications Center Frequency | Stopband Lower Cutoff (@ -3 dB) | Stopband Upper Cutoff (@ -3 dB) | Average Measured Attenuation (in Stopband) |
|---|---|---|---|
| 500 Hz | 350 Hz | 750 Hz | > -25 dB SPL |
| 1000 Hz | 750 Hz | 1500 Hz | > -25 dB SPL |
| 2000 Hz | 1500 Hz | 3000 Hz | > -25 dB SPL |
| 4000 Hz | 3000 Hz | 6000 Hz | > -25 dB SPL |
| 8000 Hz | 6000 Hz | 12000 Hz | > -25 dB SPL |

### 2.3. Electrophysiological Waveform Analysis

Following the second data collection session, the two replicates for each experimental condition (click-only, iChirp-only, and iChirp with notched noise at 0.5, 1, 2, 4, or 8 kHz) were subjected to sweep-weighted averaging, performed independently for mastoid and tiptrode electrode montages. This process yielded seven ABR waveforms per montage, with each waveform derived from 4000 sweeps. Peaks I and V were subsequently identified on these averaged waveforms. The five sweep-weighted iChirp ABR waveforms incorporating notched noise (from 0.5 to 8 kHz), obtained via mastoid and tiptrode montages, were transferred to distinct displays. These waveforms were then time-aligned according to the earliest marked peak I, and the aligned derived band responses were summed to generate one composite stacked ABR waveform per montage (μV-weighted grand averaging to sum the individual wave components). Each stacked waveform thus represented 20,000 sweeps.

ABR peak amplitudes for wave I was quantified as the voltage differential between the designated positive peak and the subsequent trough. Two independent audiologists performed the peak identifications and were blinded to the NEB of participants. Discrepancies in measurements between the audiologists were adjudicated through joint review of the waveforms.

### 2.4. Statistical Analyses

All descriptive and inferential statistical analyses were conducted using IBM SPSS Statistics (Version 26.0; IBM Corp., Armonk, NY, United States), and SAS (Version 9.4; SAS Institute Inc., Cary, NC, United States). Thresholds were averaged across ears, and DPOAEs across ears and frequencies, so each participant had one value per measure. Wave I amplitudes were z-scored within each stimulus and electrode, and continuous predictors were standardized. Sex differences in NEB were tested with Welch’s t-test and a Mann-Whitney U test.

Where participants contributed several measurements (electrodes, stimuli, conditions, or SNRs), we used linear mixed-effects models with a participant random intercept; ears were never entered separately (ABRs were recorded from the left ear). Nested models were compared with likelihood-ratio tests (maximum likelihood), individual coefficients were tested with Wald tests, and final estimates came from restricted maximum likelihood. Wave I amplitudes were z-scored within each stimulus and electrode, and continuous predictors were standardized (NEB was mean-centered in the speech models). Main models included sex, PTA346, DPOAE level, and PTAEHF as covariates, except the notched-noise models (sex only).

• Notched-noise iChirp ABRs: wave I amplitude and latency by NEB and stimulus condition, per electrode, with both electrodes in one model; NEB × electrode and NEB × condition interactions were tested..

• Stacked vs click: amplitudes from both electrodes, with an NEB × stimulus interaction (primary test) and a follow-up test of electrode dependence. The 4 kHz iChirp used the same approach with an NEB × electrode term.

• Speech in noise: CNC and AzBio scores across five SNRs, modeled with stacked and click wave I composites (3.5) or NEB (3.6). SNR interactions were tested and removed when not significant.

## 3. Results

### 3.1. Noise Exposure Background (NEB)

The annual noise exposure questionnaire provided NEB values ranging from 63.99 to 89.05 L_Aeq8760h_ (mean = 72.85, SD = 5.91) among the 34 participants. Johnson et al. (2017) suggested L_Aeq8760h_ values ≥ 79 as indicative of the highest risk for noise-induced hearing loss (NIHL); seven participants (20.6%) were at or above this value. Mean NEB was 72.78 L_Aeq8760h_ (SD = 5.32, n = 23) for females and 73.00 L_Aeq8760h_ (SD = 7.27, n = 11) for males. The difference was not statistically significant (Welch’s t(15.3) = -0.09, p = .930; mean difference = -0.22, 95% CI [-5.45, 5.01]), and a Mann-Whitney test gave the same result (U = 124.0, p = .927).

### 3.2. Hearing thresholds and otoacoustic measures

All participants had normal hearing thresholds (≤ 15 dB HL). For each participant, thresholds were averaged across ears to obtain PTA346 and PTAEHF (average of 10, 12.5, and 14kHz), and DPOAE amplitudes were averaged across ears and test frequencies (f2 from 3 to 6 kHz). These measures were included as covariates in the analyses reported in Sections 3.4 to 3.6, which examined wave I amplitude, speech-in-noise performance, and NEB, to account for variation related to subclinical cochlear function. The notched-noise iChirp analyses (Section 3.3) were adjusted for sex, notch condition, and electrode only. The mean and confidence interval of hearing thresholds including PTA346 and PTAEHF are shown in **Fig. 2**.

**Figure 2.**
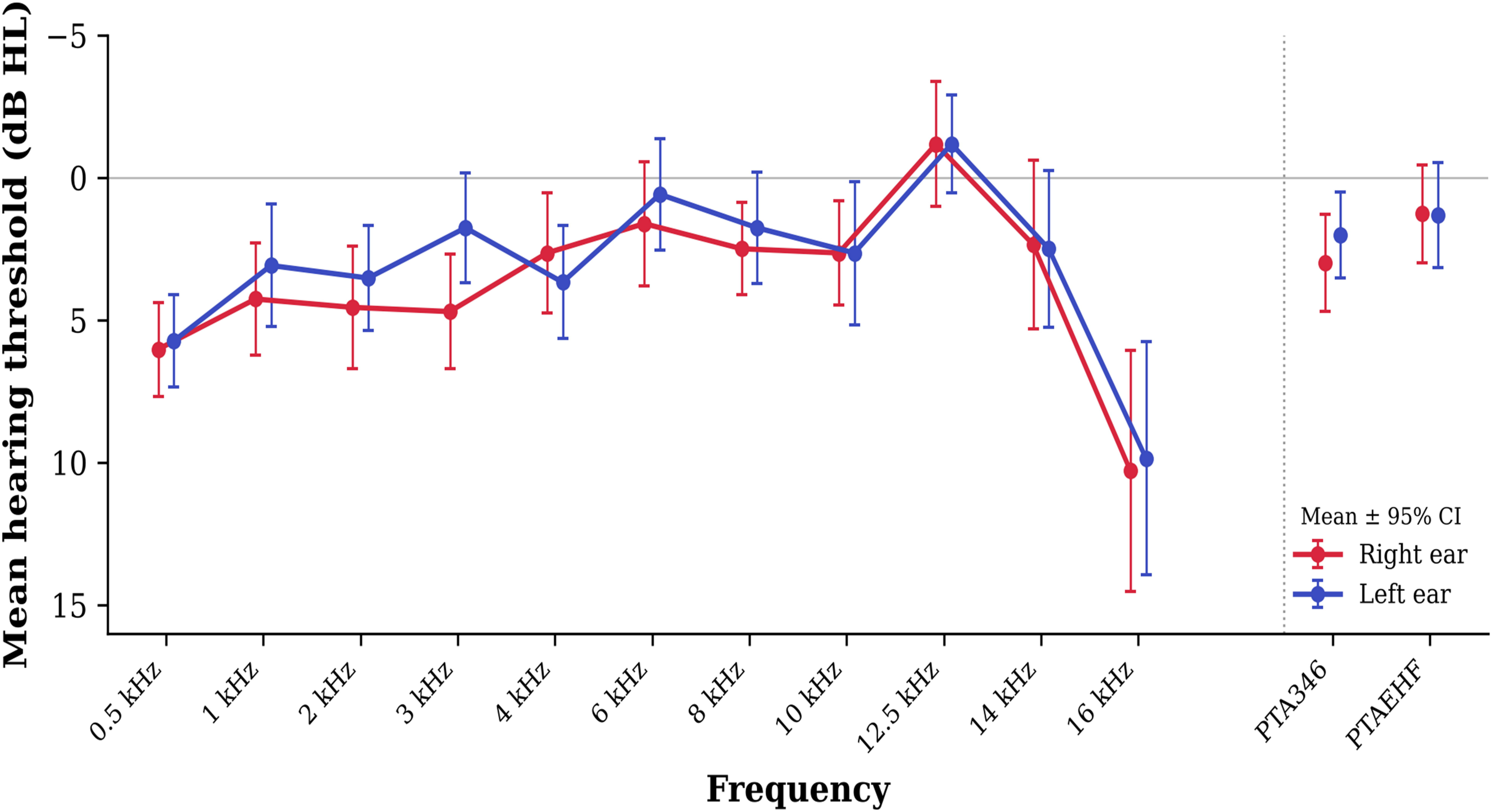
Mean audiometric thresholds (dB HL) for the right (red) and left (blue) ears across 0.5 to 16 kHz, with the pure-tone averages PTA346 (3, 4, and 6 kHz) and PTAEHF (10, 12.5, and 14 kHz) shown to the right of the dotted line (n = 34). Points are means and error bars are 95% confidence intervals. The y-axis is inverted so that poorer thresholds plot lower. All participants had thresholds of 15 dB HL or better.

#### 3.3. iChirp ABRs and NEB

iChirp ABRs were recorded with mastoid and tiptrode electrodes in six stimulus conditions: iChirp without notched noise (Condition 1) and iChirp with notched noise centered at 0.5, 1, 2, 4, and 8 kHz (Conditions 2 to 6). We next examined whether NEB was associated with iChirp wave I amplitude and latency across the notched-noise conditions. Linear mixed-effects models with a random intercept for participant were fitted to wave I amplitude (z-scored within electrode) and wave I latency (ms) from both electrodes, with NEB, sex, notch condition (8 kHz notch as reference), and electrode as predictors. NEB was not significantly associated with amplitude (β = -.161, 95% CI [-.343, .021] *p* = .084) or latency (−0.073 ms, 95% CI [-0.169, 0.023], *p* = .136; APPENDIX-A). The estimates were similar at the mastoid and tiptrode (NEB × electrode: amplitude *p* = .705, latency *p* = .885). The NEB slope for amplitude varied across notch conditions (NEB × condition, χ²(5) = 14.95, p = .011). Sex was not significantly associated with either outcome (amplitude *p* = .348; latency *p* = .482).

### 3.4. Association Between Noise Exposure and Wave I Amplitude Across ABR Stimuli and Electrode Montages

To compare the NEB associations of the stacked and click ABRs, we fitted a linear mixed-effects model with a random intercept for participant to z-scored wave I amplitudes from both electrodes (two stimuli × two electrodes; 136 observations from 34 participants). Amplitudes were z-scored within each stimulus and electrode. Fixed effects were NEB, stimulus type (stacked or click), the NEB × stimulus type interaction, electrode, sex, PTA346, DPOAE level, and PTAEHF (Table 2). The NEB × stimulus type interaction was significant (β = -.480, SE = .154, 95% CI [-.782, -.179], *p* = .002; likelihood-ratio test, χ²(1) = 9.57, *p* = .002), indicating that the association between NEB and wave I amplitude differed between the two stimuli (Fig. 3).

**Table 2.** Linear mixed-effects model for wave I amplitude.

| **Predictor** |  | **E** |  |
|---|---|---|---|
| NEB slope, stacked ABR | .332 | 132 | 012 |
| NEB slope, click ABR | 148 | 132 | 261 |
| NEB × stimulus (stacked - click) | .480 | 154 | 002 |
| Sex (female vs male) | 344 | 277 | 214 |
| PTA346 | .044 | 135 | 744 |
| DPOAE level | .009 | 128 | 943 |
| PTAEHF | 130 | 134 | 333 |

*Note.* n = 34; 136 observations**.** Linear mixed-effects model with a random intercept for participant (variance = 0.179), fitted to wave I amplitudes z-scored within each stimulus and electrode (tiptrode and mastoid, stacked and click ABR). Continuous predictors were standardized; β values are in SD units. NEB slopes for each stimulus are from the same model, using the corresponding stimulus as the reference category. Likelihood-ratio test for NEB × stimulus: χ²(1) = 9.57, p = .002. Stimulus and electrode were included as fixed effects but are not tabulated; their main effects were zero by construction because amplitudes were z-scored within each stimulus and electrode.

**Figure 3.**
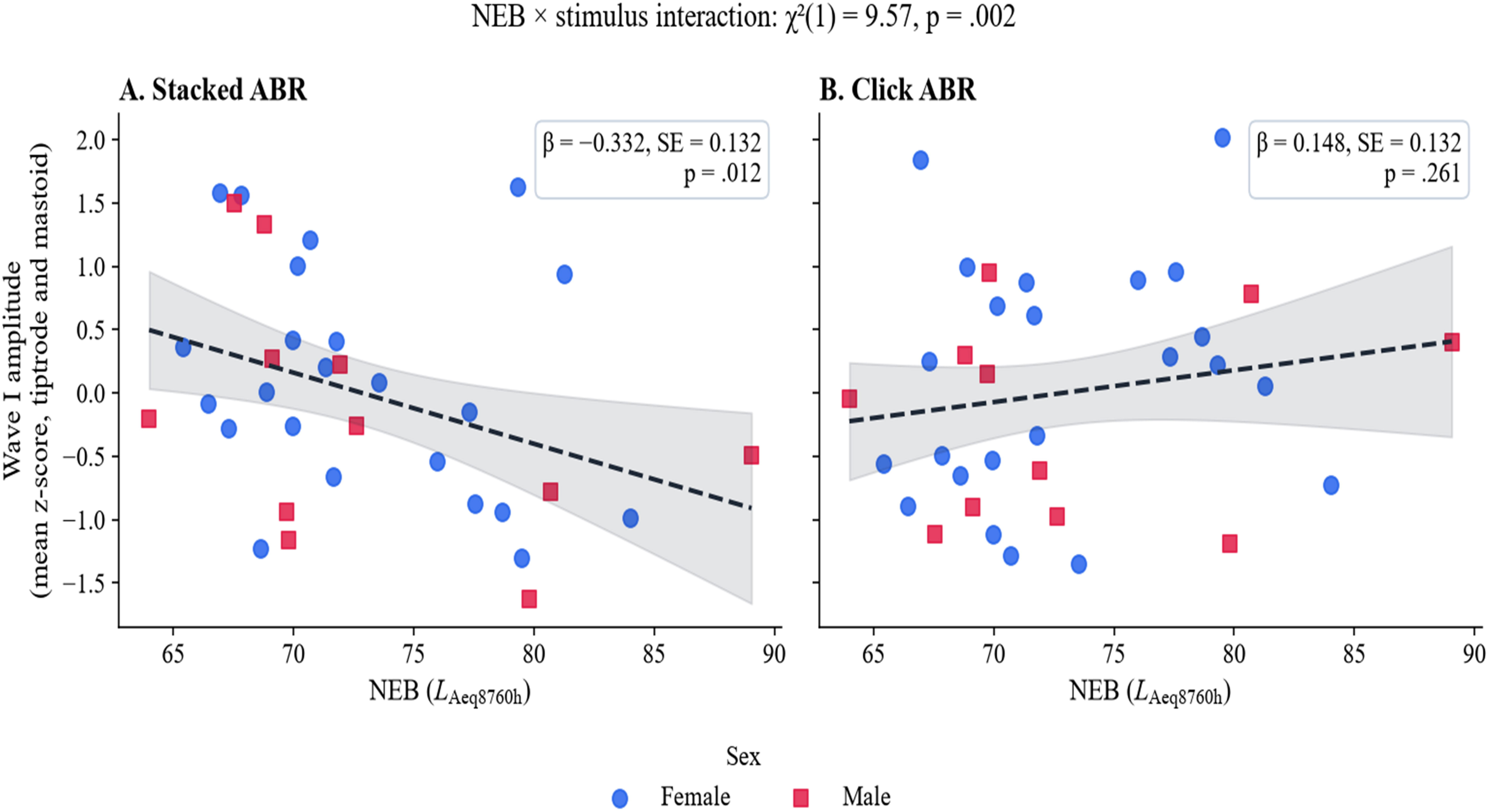
Association between noise exposure background (NEB, LAeq8760h) and wave I amplitude for (A) stacked ABR and (B) click ABR (n = 34). Each point is one participant’s mean of the z-scored tiptrode and mastoid amplitudes, shown for display only (females, blue circles; males, red squares). In the statistical model, the two electrode values were entered as separate repeated measurements with a participant random intercept. Dashed lines and shaded 95% confidence bands are predictions from the linear mixed-effects model in Table 2 at average covariate values. β is the change in amplitude (SD) per 1 SD increase in NEB. The NEB × stimulus interaction was significant (χ²(1) = 9.57, p = .002).

NEB was negatively associated with stacked ABR wave I amplitude (β = -.332, SE = .132, 95% CI [-.591, -.073], *p* = .012), such that participants with higher noise exposure had smaller wave I amplitudes as reflected in Figure 3 (pane A). In contrast, NEB was not significantly associated with click ABR wave I amplitude (β = .148, SE = .132, 95% CI [-.110, .407], *p* = .261), and the estimate was in the opposite direction (Figure 3, panel B). None of the covariates (sex, PTA346, DPOAE level, PTAEHF) was significantly associated with wave I amplitude (all p ≥ .214; Table 2).

Subsequently we also assessed whether the stacked–click difference depended on the recording electrode. The three-way interaction (NEB × stimulus × electrode) was not significant (χ²(1) = 0.44, *p* = .508). The stacked–click difference in the NEB slope was -.580 at the tiptrode (95% CI [-1.051, -.110], *p* = .016) and -.380 at the mastoid (95% CI [-.864, .104], *p* = .124), indicating differences in the same direction at both electrodes. For illustration only, grand-averaged, wave I-aligned stacked ABR waveforms are shown in Fig. 4 for participants with the highest 20% of NEB values (n = 7) and the lowest 20% (n = 7), at the tiptrode and mastoid electrodes. These groups were not compared statistically; all inferential analyses treated NEB as a continuous variable.

**Figure 4.**
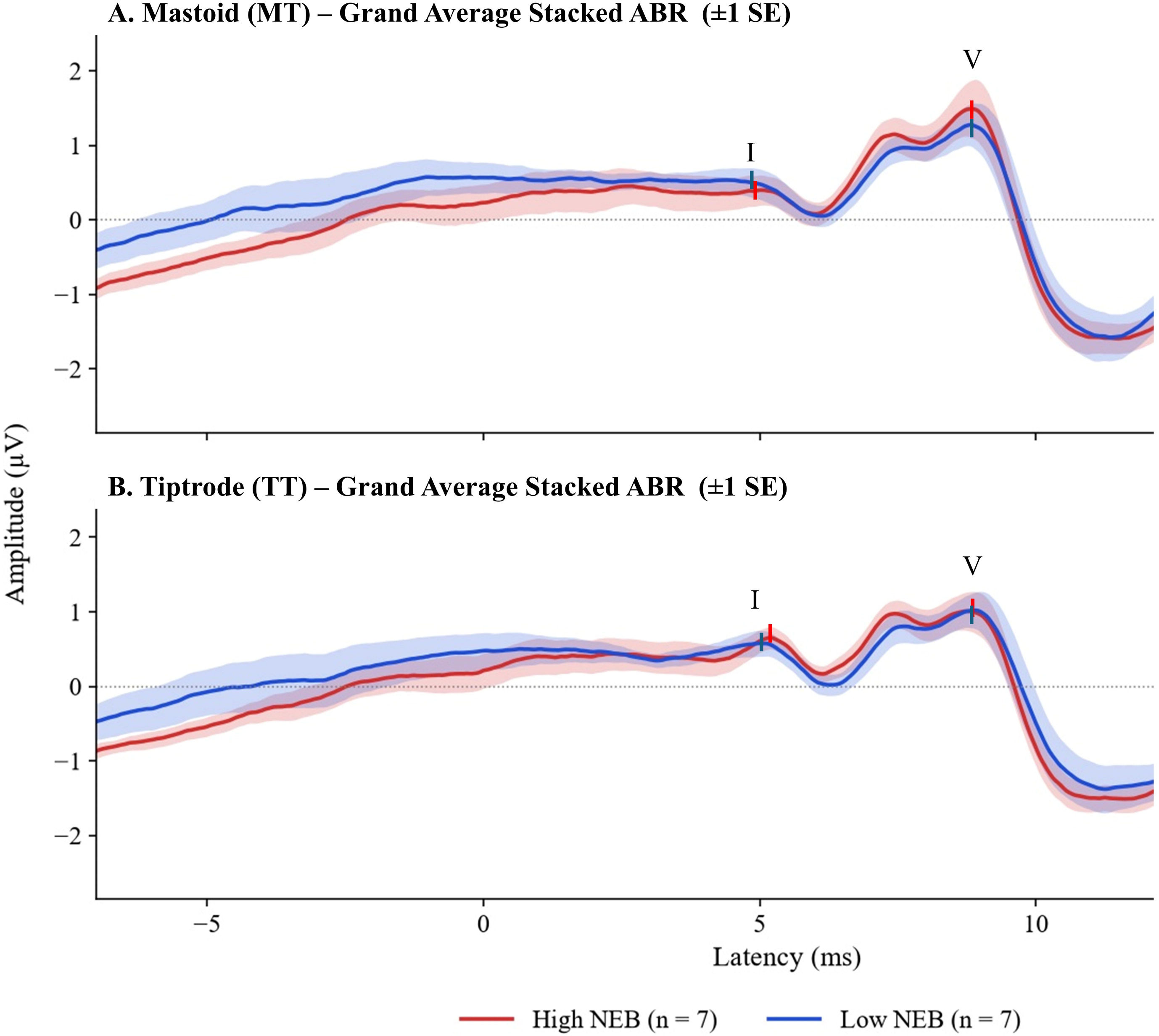
Grand-averaged, wave I-aligned stacked ABR waveforms (±1 SE) for the highest 20% (High NEB, red; n = 7) and lowest 20% (Low NEB, blue; n = 7) of NEB values, recorded at (A) the mastoid and (B) the tiptrode electrode. Peaks I and V are labeled. Groups are for illustration only and were not compared statistically. Latencies are referenced to iChirp stimulus onset, so wave V appears later than in click-evoked ABRs.

We conducted an additional analysis of the association between NEB and 4 kHz iChirp ABR wave I amplitude. The rationale for this analysis is that previous studies of NICS in humans have typically used 4 kHz tone-burst stimuli (Bramhall et al., 2017; Stamper & Johnson, 2015). The choice of this frequency may also reflect the susceptibility of the 4 kHz cochlear region to noise-induced damage (Moore et al., 2022). The outcome revealed that 4 kHz iChirp wave I amplitude was not significantly associated with NEB. In a linear mixed-effects model with a random intercept for participant, fitted to amplitudes (z-scored within electrode) from both electrodes and adjusted for electrode, sex, PTA346, DPOAE level, and PTAEHF, the NEB slope was β = -.140, (95% CI [-.427, .146], *p* = .338), and it did not differ between electrodes (NEB × electrode, χ²(1) = 1.00, *p* = .318).

### 3.5. ABR wave I amplitude and Speech in Noise Measures

The second objective was to determine whether stacked ABR wave I amplitude is more strongly related to word recognition in noise than click ABR wave I amplitude. For this, a linear mixed-effects model with a random intercept for participant was fitted to CNC scores at the five SNRs. Stacked and click wave I amplitudes were entered together as predictors, each computed as the mean of the participant’s z-scored tiptrode and mastoid amplitudes. SNR, sex, PTA346, DPOAE level, and PTAEHF were included as covariates. The two composites were weakly and negatively correlated (r = -.14). Neither slope varied significantly across SNRs (wave I × SNR, χ²(8) = 5.44, *p* = .709), so slopes were averaged across SNRs.

In the combined model, stacked wave I amplitude showed a positive but non-significant association with CNC scores (B = 1.01 percentage points per SD, 95% CI [-0.29, 2.32], *p* = .127; Fig. 5A), whereas the click wave I association was slightly negative and non-significant (B = -0.60, 95% CI [-1.92, 0.73], *p* = .379; Fig. 5B). The difference between the two slopes was 1.61 points (95% CI [−0.11, 3.33]; about 0.40 SD of participants’ mean CNC scores) and was not statistically significant by the Wald test (p = .066), although the likelihood-ratio test gave p = .045 (χ²(1) = 4.00; Fig. 5). This result is therefore inconclusive.

**Figure 5.**
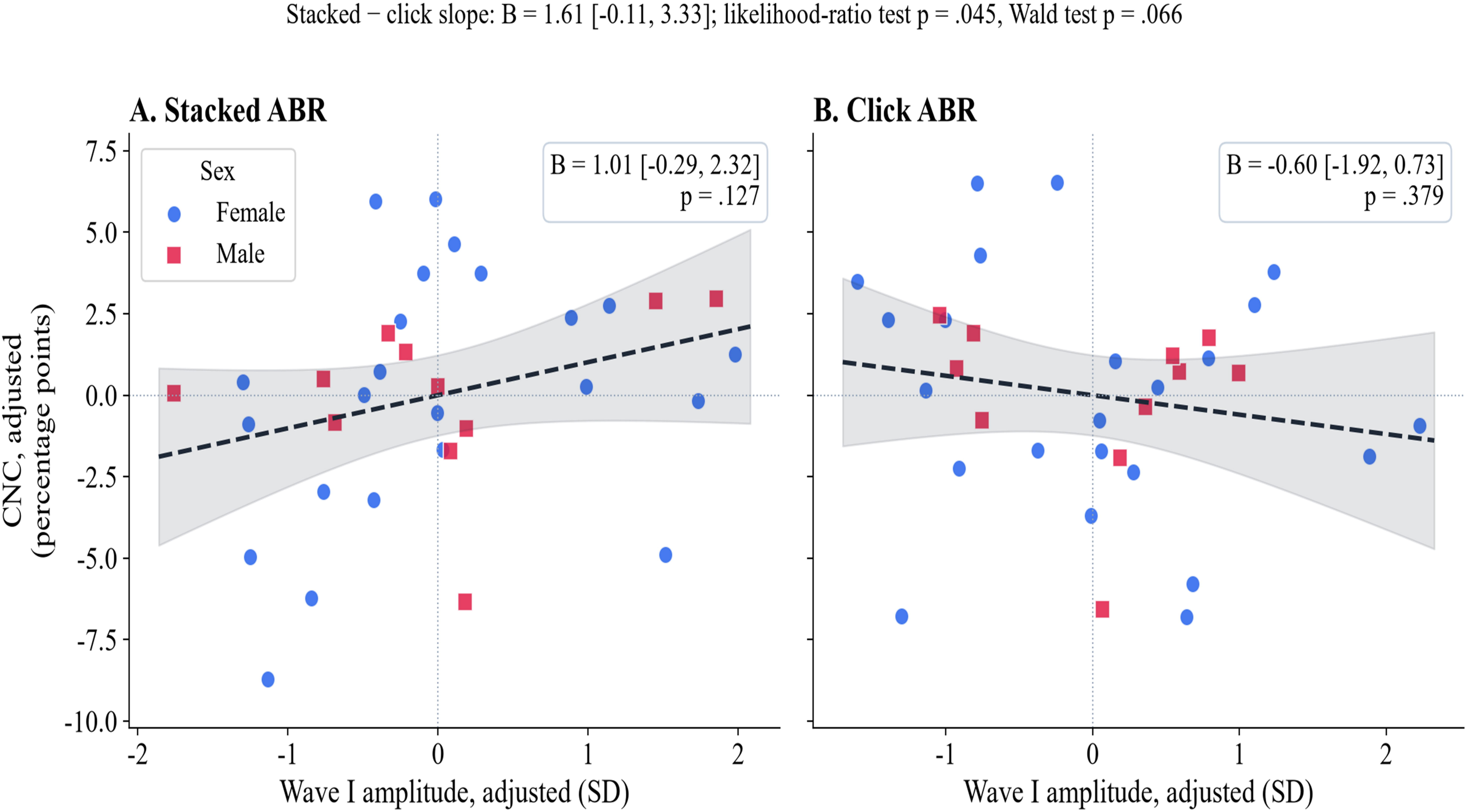
Association between wave I amplitude and CNC word recognition in noise for (A) stacked ABR and (B) click ABR (n = 34). Each point is one participant (females, blue circles; males, red squares), with wave I amplitude (SD) and CNC score (percentage points) adjusted for the model covariates. Dashed lines and shaded 95% confidence bands show the mixed-model slopes. Stacked − click slope difference: 1.61 points (95% CI [−0.11, 3.33]; likelihood-ratio test p = .045; Wald test p = .066).

The same approach was applied to sentence recognition in noise. The wave I × SNR interaction was not significant (χ²(8) = 9.73, *p* = .285; stacked × SNR, χ²(4) = 8.18, *p* = .085; click × SNR, χ²(4) = 2.40, *p* = .662), so slopes were averaged across SNRs. Neither stacked nor click wave I amplitude was significantly associated with AzBio scores (stacked: B = 0.18 percentage points per SD, 95% CI [-1.12, 1.47], *p* = .789, Fig. 6A; click: B = -0.12, 95% CI [-1.44, 1.20], *p* = .857, Fig. 6B). The slopes did not differ significantly (difference = 0.30 points, 95% CI [-1.41, 2.01], about 0.08 SD of participants’ mean AzBio scores; likelihood-ratio test, χ²(1) = 0.15, *p* = .701; Wald test, *p* = .732; Fig. 6). None of the covariates was significantly associated with AzBio scores, although female sex showed a trend toward higher scores (B = 3.22, 95% CI [-0.14, 6.59], *p* = .061).

**Figure 6.**
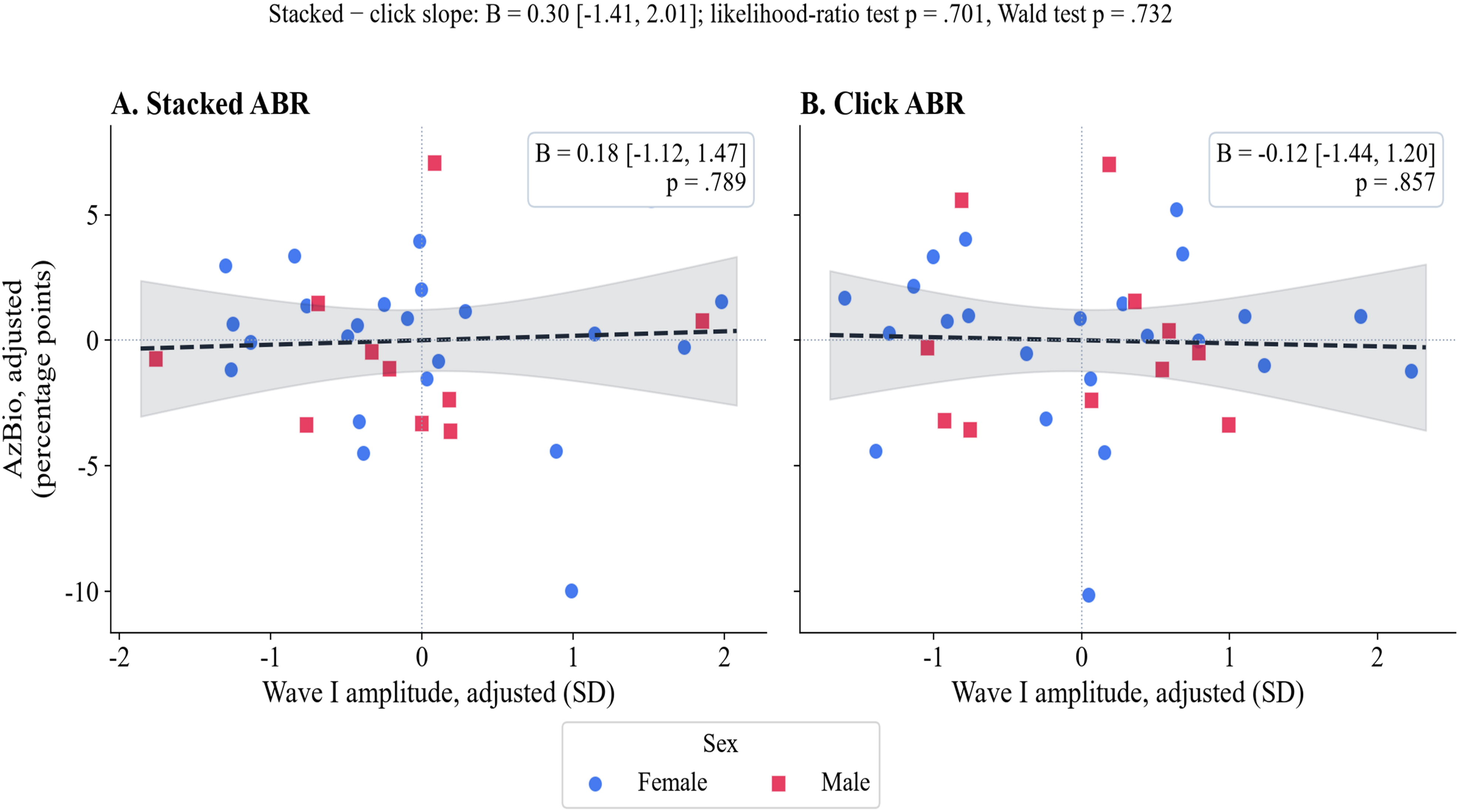
Association between wave I amplitude and AzBio sentence recognition in noise for (A) stacked ABR and (B) click ABR (n = 34). Points, lines, bands and the model are as described for Figure 5, with AzBio scores (percentage points, adjusted) on the y-axis. The stacked − click slope difference was 0.30 points (95% CI [−1.41, 2.01]; likelihood-ratio test p = .701; Wald test p = .732).

### 3.6. NEB and Speech in Noise Measures

The association between NEB and word recognition in noise was examined using a linear mixed-effects model with a random intercept for participant fitted to CNC scores at the five SNRs, with NEB (mean-centered), SNR, sex, PTA346, DPOAE level, and PTAEHF as fixed effects. The NEB × SNR interaction was not significant (χ²(4) = 3.06, *p* = .547) and was removed, so NEB was evaluated as an average slope across SNRs. NEB was negatively associated with CNC scores (B = -0.267 percentage points per dB, 95% CI [-0.467, -0.067], *p* = .009; likelihood-ratio test, χ²(1) = 7.46, *p* = .006; Table 3;Fig. 7A). This corresponds to 1.58 percentage points lower CNC scores per SD of NEB (95% CI [-2.76, -0.40]), or about 0.39 SD of participants’ mean CNC scores. The association was similar in unadjusted (B = -0.277, *p* = .012) and sex-only models (B = -0.281, *p* = .007), and it became stronger when the participant with the highest NEB was excluded (B = -0.380, 95% CI [-0.601, -0.159], *p* = .001). Covariate effects are shown in Table 3; PTA346 was the only covariate with a significant association (B = 1.61 per SD, p = .034), with poorer thresholds accompanying better scores, opposite to the expected direction. Adding the three hearing covariates (PTA346, DPOAE level, and PTAEHF) changed the NEB estimate only slightly (from -0.281 to -0.267).

**Table 3.**
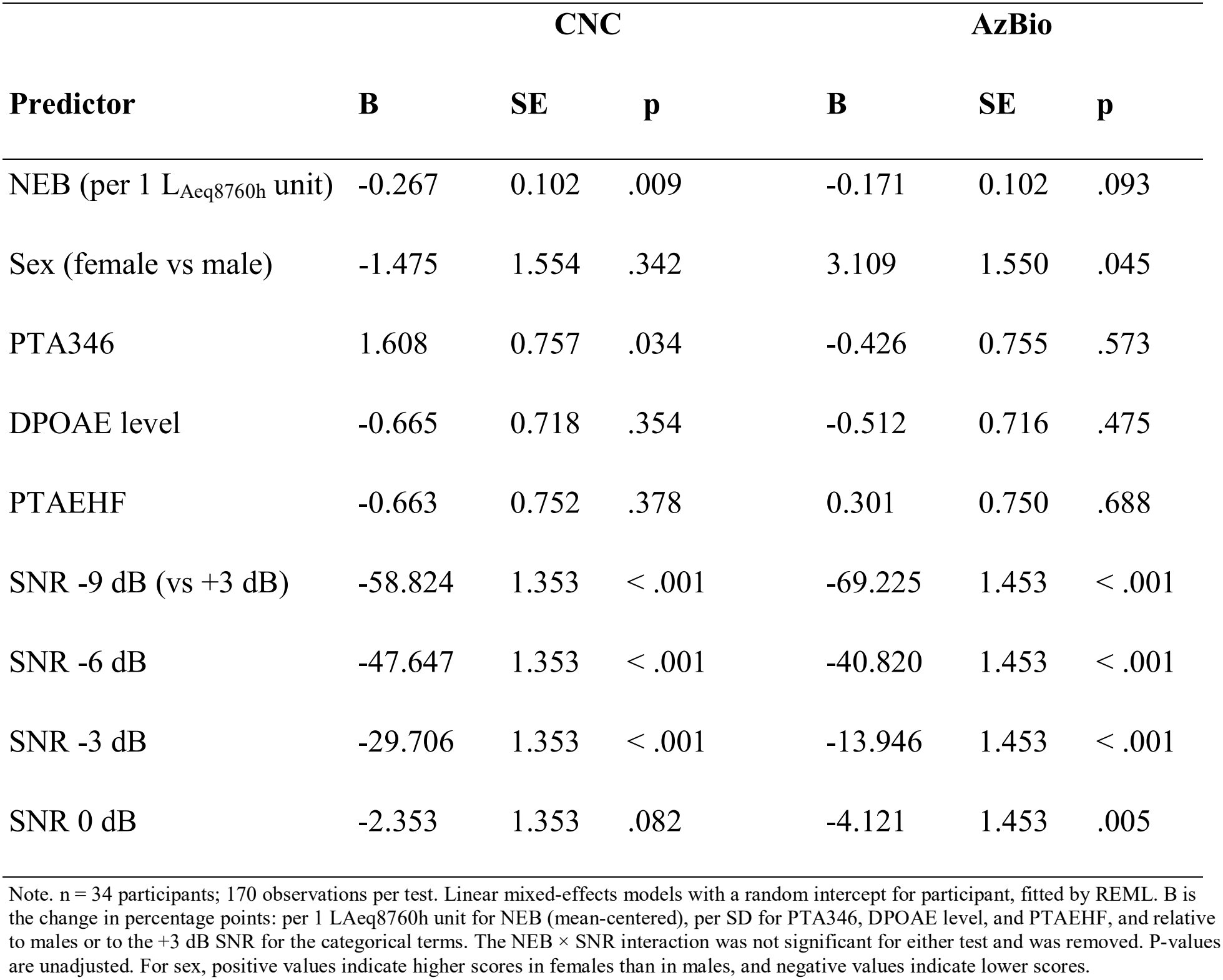
Linear mixed-effects model for CNC and AzBio performance with NEB as predictor.

|  | **CNC** |  |  | **AzBio** |  |  |
| **Predictor** | **B** | **SE** | **p** | **B** | **SE** | **p** |
|---|---|---|---|---|---|---|
| NEB (per 1 L<sub>Aeq8760h</sub> unit) | -0.267 | 0.102 | .009 | -0.171 | 0.102 | .093 |
| Sex (female vs male) | -1.475 | 1.554 | .342 | 3.109 | 1.550 | .045 |
| PTA346 | 1.608 | 0.757 | .034 | -0.426 | 0.755 | .573 |
| DPOAE level | -0.665 | 0.718 | .354 | -0.512 | 0.716 | .475 |
| PTAEHF | -0.663 | 0.752 | .378 | 0.301 | 0.750 | .688 |
| SNR -9 dB (vs +3 dB) | -58.824 | 1.353 | < .001 | -69.225 | 1.453 | < .001 |
| SNR -6 dB | -47.647 | 1.353 | < .001 | -40.820 | 1.453 | < .001 |
| SNR -3 dB | -29.706 | 1.353 | < .001 | -13.946 | 1.453 | < .001 |
| SNR 0 dB | -2.353 | 1.353 | .082 | -4.121 | 1.453 | .005 |

Note. n = 34 participants; 170 observations per test. Linear mixed-effects models with a random intercept for participant, fitted by REML. B is the change in percentage points: per 1 LAeq8760h unit for NEB (mean-centered), per SD for PTA346, DPOAE level, and PTAEHF, and relative to males or to the +3 dB SNR for the categorical terms. The NEB × SNR interaction was not significant for either test and was removed. P-values are unadjusted. For sex, positive values indicate higher scores in females than in males, and negative values indicate lower scores.

**Figure 7.**
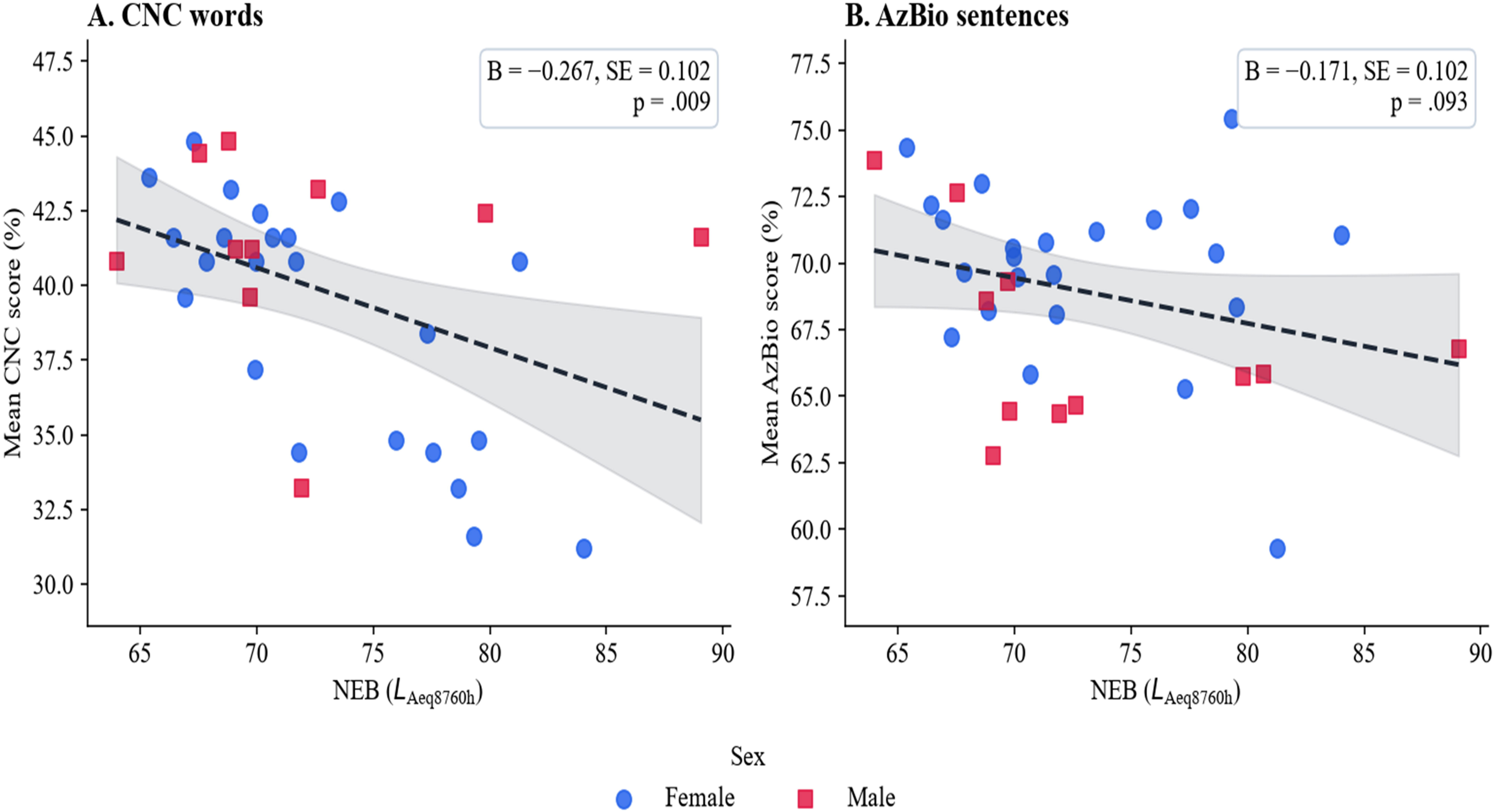
Association between noise exposure background (NEB, LAeq8760h) and speech recognition in noise for (A) CNC words and (B) AzBio sentences (n = 34). Each point is one participant’s mean score across the five SNRs (females, blue circles; males, red squares). Dashed lines and shaded 95% confidence bands show model-predicted values at average covariate values. B, SE and p are from linear mixed-effects models with a random intercept for participant, fitted to scores at all five SNRs. B is the change in score (percentage points) per 1 LAeq8760h unit of NEB.

A parallel analysis examined whether NEB was associated with sentence recognition in noise, using the same mixed-effects model fitted to AzBio scores at the five SNRs. The NEB × SNR interaction was not significant (χ²(4) = 2.29, p = .682) and was therefore removed from the model. NEB showed a negative but non-significant association with AzBio scores (B = -0.171 percentage points per L_Aeq8760h_ unit, 95% CI [-0.370, 0.028], *p* = .093; likelihood-ratio test, χ²(1) = 3.27, *p* = .070; Table 3; Fig. 7B). This corresponds to -1.01 percentage points per SD of NEB (95% CI [-2.19, 0.17]), or about -0.28 SD of participants’ mean AzBio scores (95% CI [-0.61, 0.05]). The estimate was similar in unadjusted (B = -0.171, p = .098) and sex-only models (B = -0.167, *p* = .088) and when the participant with the highest NEB was excluded (B = -0.204, 95% CI [-0.438, 0.031], *p* = .089). Because the confidence interval included both a moderate negative association and no association, this result is inconclusive. Female sex was associated with higher AzBio scores (B = 3.11, 95% CI [0.07, 6.15], *p* = .045), whereas no significant associations were found for PTA346, DPOAE level, or PTAEHF (all *p* ≥ .475).

## 4. Discussion

In this study, we employed a stacked auditory brainstem response (ABR) technique to examine the effects of noise exposure background (NEB) on auditory electrophysiological measures. We recruited college students with normal hearing who represented a broad range of noise-exposure histories. Participants completed the Noise Exposure Questionnaire (NEQ; (Johnson et al., 2016), which provides an LAeq8760h value, an estimate of annual NEB. The rationale for using the stacked ABR technique was based on our hypothesis that stacking frequency-specific ABRs obtained with the iChirp stimulus and notched noise, and aligning them by wave I latency, would yield a more reliable and robust measure of wave I amplitude that could be associated with NEB. We also examined whether stacked ABR wave I amplitude and NEB were associated with speech-in-noise recognition, using both word (CNC) and sentence (AzBio) tests. Fig. 8 summarizes the associations tested across cochlear measures, ABR wave I measures, and speech-in-noise performance. Peak I-aligned stacked ABR wave I amplitude was negatively associated with NEB, while the click ABR wave I amplitude was not associated with NEB. Cochlear measures (PTA346, DPOAE, and PTAEHF) were also not associated with NEB. Neither the Stacked ABR wave I amplitude nor the click ABR wave I amplitude was associated with speech-in-noise performance on either the CNC or AzBio test. NEB was negatively associated with word recognition in noise (CNC) but not with sentence recognition (AzBio). These findings are only partly consistent with previous work (Bhatt et al., 2022; Bramhall et al., 2017; Liberman et al., 2016). Studies of noise-exposed groups have differed in the populations examined, the noise exposure measures, and the speech tasks used. For example, speech-in-noise effects were reported only under the most demanding conditions in Liberman et al. (2016), and the veteran sample with firearm exposure in Bramhall et al. (2017) had exposure levels well above those in our university sample.

**Figure 8.**
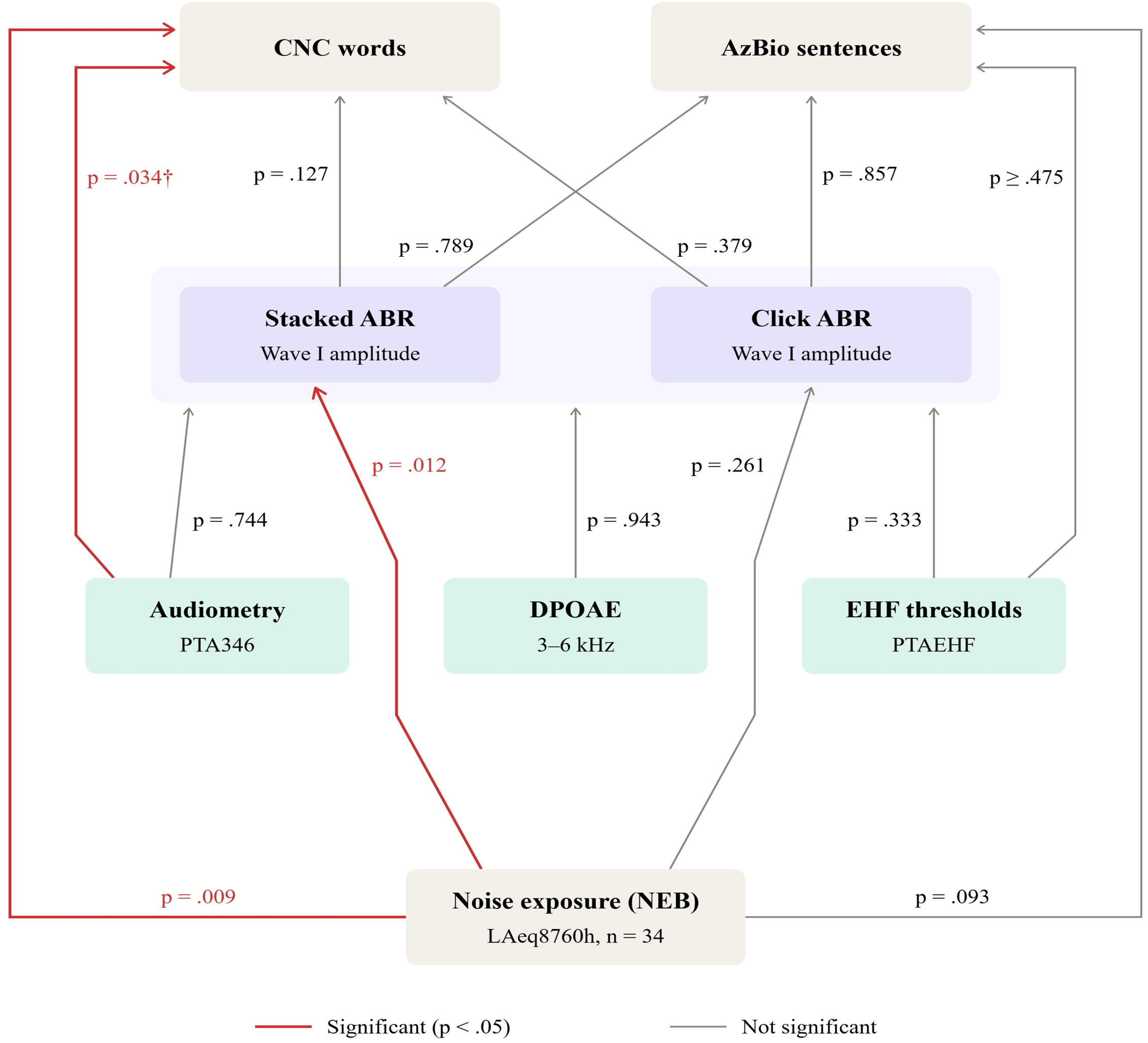
Summary of the associations tested, from NEB (bottom) through cochlear measures (PTA346, DPOAE, PTAEHF) and stacked and click wave I amplitude to speech recognition (CNC, AzBio; top). Red arrows, p < .05; grey arrows, p ≥ .05 (unadjusted; Tables 2 and 3, Figs. 5 and 6). †PTA346–CNC was in the unexpected direction (poorer thresholds, better scores) and is considered exploratory. DPOAE and PTAEHF were not significantly associated with CNC (p = .354 and .378).

### 4.1. The relationship between NEB and SABR measures

NEB ranged from 63.99 to 89.05 L_Aeq8760h_ (mean 72.85, SD 5.91). Assuming a 3-dB exchange rate, the mean corresponds to about 80 dBA for 5 hours per day every day, or 79 dBA for 8 hours per day, 5 days per week. The lowest and highest values correspond to about 71 and 96 dBA for 5 hours per day. Seven participants (20.6%) were at or above 79 LAeq8760h, so most participants had moderate exposure in absolute terms, with a smaller group exposed at levels typically considered high risk. Exposure in the higher group came mainly from musical instruments, commercial sporting events, and heavy equipment (Appendix B), whereas the lowest values reflected routine daily activities.

In the present study, a negative association was found between NEB and stacked ABR wave I amplitude across the tiptrode and mastoid recordings (β = −.332). The association was observed in a model adjusted for sex, DPOAE level, PTAEHF, and PTA346. Previous human studies of cochlear synaptopathy have reported associations between click-evoked wave I amplitude and noise exposure (Bhatt et al., 2022; Bramhall et al., 2020, 2017; Kikidis et al., 2020; Liberman et al., 2016; Greta C Stamper and Johnson, 2015a; Suresh and Krishnan, 2020) , although findings across studies are mixed. In the present study, click ABR wave I was not associated with NEB, and the NEB association differed significantly between the two stimuli. This finding is consistent with the stacked ABR being more sensitive to subtle neural loss than the click but does not establish it.

The difference between the stacked and click ABRs in their association with NEB did not vary significantly by electrode. The difference was in the same direction at both recording sites, although it reached statistical significance only at the tiptrode. Although the tiptrode sits closer to the generator of wave I, the distal portion of the auditory nerve, and tends to yield larger amplitudes and a higher signal-to-noise ratio than the mastoid electrode (Atcherson et al., 2012), the present results do not demonstrate that either electrode is superior for detecting noise-related differences.

A possible explanation for the difference between stimuli is measurement-related. Click-evoked wave I reflects summed activity from cochlear regions whose responses arrive at different latencies, so their contributions may partially cancel. The stacked ABR approach was originally applied to wave V (Don et al., 1997). Aligning frequency-specific responses on wave I before summing may reduce this cancellation and could yield a larger, more stable estimate of wave I amplitude. A measure with a better signal-to-noise ratio may detect smaller reductions in auditory nerve output, such as the synaptic loss reported after noise exposure in animals (Furman et al., 2013; Suthakar and Liberman, 2021). This explanation was not tested directly here.

### 4.2. Stacked ABR wave I amplitude and speech-in-noise measures

The functional relevance of stacked ABR wave I amplitude as a marker of cochlear synaptopathy was also evaluated by examining its association with speech-in-noise performance. If cochlear deafferentation contributes to difficulty understanding speech in noise, listeners with smaller wave I amplitudes would be expected to perform more poorly. We found no reliable association between stacked ABR wave I amplitude and speech-in-noise performance on either the CNC or AzBio test when stacked and click wave I amplitudes were entered together in mixed-effects models across the five SNRs. Click ABR wave I amplitude was likewise not significantly associated with either test. For CNC scores, the stacked ABR estimate was positive and the click ABR estimate slightly negative; however, the difference between them was borderline and depended on the statistical test used (likelihood-ratio test, p = .045; Wald test, p = .066). For AzBio scores, the two slopes did not differ significantly. We therefore interpret these findings as inconclusive rather than as evidence of a link between stacked ABR wave I amplitude and speech-in-noise performance, or of a clear advantage over the click ABR.

Several explanations are consistent with these results, and the present data cannot distinguish among them. First, if NICS contributes to speech-in-noise difficulty, its effect may be small in normal-hearing young adults, and a sample of 34 participants provides limited power to detect it. Second, performance on both tests depends on factors beyond auditory nerve integrity, including central auditory processing, cognition, and linguistic knowledge (DiNino et al., 2022), which add variability that a single peripheral measure may not explain. Third, ceiling effects limited AzBio scores at the easier SNRs (mean performance was about 95% at +3 dB SNR), which reduces the range available to reveal an association. The pattern of a significant association between stacked ABR wave I amplitude and NEB, without an association with speech-in-noise performance, resembles the findings of Grose et al. (2017), who reported an association between the wave I/wave V ratio and noise exposure but no effects on behavioral measures of suprathreshold processing. It is also consistent with Prendergast et al. (2017), who found no clear relationship between noise exposure and behavioral measures in young adults with normal audiograms. Because stacked wave I amplitude was not significantly related to speech-in-noise performance, these data do not establish a pathway from NEB through wave I amplitude to speech recognition. Differences in how noise exposure is measured, in the speech-in-noise tests used, and in the populations studied may account for discrepancies across studies.

These analyses had several limitations. The sample was modest, and each model included six participant-level predictors (stacked and click wave I amplitude, sex, PTA346, DPOAE level, and PTAEHF) plusSNR, which is a large number for 34 participants and may reduce precision. Performance on AzBio was also near ceiling at the easier SNRs. Future studies with larger samples, a single prespecified speech-in-noise outcome (for example, the SNR yielding 50% correct), and tests that avoid ceiling effects would allow a more rigorous evaluation of whether wave I amplitude predicts speech-in-noise performance.

### 4.3. Speech In noise measures and NEB

In the present study, a significant association was observed between NEB and word recognition in noise measured using the CNC test, partly consistent with prior work supporting the utility of speech-in-noise measures for detecting early noise-induced auditory changes (Bhatt et al., 2022; Liberman et al., 2016; Mepani et al., 2020; Ridley et al., 2018; Washnik et al., 2023). However, other investigations examining electrophysiological and perceptual outcomes in normal-hearing adults have reported no significant association between noise exposure history and speech-in-noise performance (Guest et al., 2018; Johannesen et al., 2019; Prendergast et al., 2017b; Yeend et al., 2017). These inconsistent findings may partly be attributed to methodological differences across studies, including variations in stimulus complexity and the difficulty level of the speech-in-noise tasks employed. For example, some studies have utilized sentence-based measures such as the Listening in Spatialized Noise-Sentences (LiSN-S) test high-cue condition, which may be influenced by higher-order cognitive and linguistic factors (Valderrama et al., 2018b; Yeend et al., 2017). Other studies involving participants with high noise exposure histories have used speech-in-noise measures such as the words in noise (WIN) test (Fulbright et al., 2017a; Grinn et al., 2017a). However, the WIN test was administered in these studies at signal-to-noise ratios (SNRs) ranging from 0 to 30 dB, which are relatively higher and therefore less challenging than the SNRs used for the CNC test in the present study. It has been suggested that speech-in-noise tasks with greater perceptual difficulty may be more sensitive for detecting subtle effects of noise exposure on auditory performance (Le Prell, 2019). Supporting this view, a comprehensive systematic review by DiNino et al. (2021) reported that speech-in-noise tests using low SNRs and stimuli that minimize lexical, syntactic, and semantic cues - thereby emphasizing fine sensory processing-are more likely to reveal synaptopathy-related deficits in speech perception.

One possible explanation for the association between NEB and CNC performance is subclinical outer hair cell (OHC) dysfunction. DPOAE level and PTAEHF were not significantly associated with CNC or AzBio scores (Table 3). PTA346 was positively associated with CNC performance (B = 1.61, *p* = .034; poorer thresholds, better scores), which is the opposite of the expected direction and was not corrected for multiple comparisons, so we interpret it cautiously. The NEB estimate for CNC changed little between the sex-only model and the model that added these cochlear measures (B = -0.281 and -0.267, respectively). Thus, the measured cochlear variables did not appear to explain the association, although this adjustment is not a formal mediation test. Nevertheless, non-significant associations are not evidence of no effect, and a contribution of subclinical OHC dysfunction to speech-in-noise performance cannot be excluded. All participants also had normal audiometric thresholds, so these findings may not apply to listeners with elevated thresholds.

In contrast to the observed effect of NEB on word recognition in noise measured using the CNC test, no significant association was found between NEB and sentence recognition in noise as measured with the AzBio test. However, both estimates were negative, the AzBio result was inconclusive, and the difference between tests was not formally tested. Any discrepancy may be partly attributable to differences in the stimuli employed by the two tests. Cognitive and linguistic factors are likely to exert a relatively greater influence on performance in the AzBio test, which uses sentences, compared to the CNC test, which uses isolated words. Although sentences provide a more ecologically valid stimulus with greater face validity, the availability of contextual cues enhances intelligibility and can mask subtle deficits in basic auditory processing, making it more challenging to isolate the contribution of peripheral hearing function (Wilson and McArdle, 2005). Supporting this, several studies have reported that adults typically require approximately 6–7 dB higher signal-to-noise ratios (SNRs) to achieve comparable recognition of isolated words versus sentences, with words consistently requiring higher SNRs than sentences (Miller et al., 1951; O’Neill, 1957).

Additionally, females scored higher than males on the AzBio test (B = 3.11, *p* = .045), whereas the sex difference on the CNC test was not significant (B = -1.48, *p* = .342). The AzBio finding aligns with some studies reporting superior performance in female (Sahu and Barman, 2025; Yumba, 2022). The non-significant CNC finding is in line with studies that found no significant sex-related differences in speech-in-noise ability (Bhatt et al., 2022; Washnik et al., 2023), whereas Athreya et al. (2025) reported better speech-in-noise performance in males. The inconsistencies reported here and across the literature require follow-up work to clarify the role that biological sex plays in speech-in-noise performance.

### 4.4. Limitations

Several methodological considerations may have influenced the outcomes of this study and should be taken into account when interpreting the findings. First, the relatively small sample size and unequal gender distribution within the cohort (23 females and 11 males) represent potential limitations. The small sample limits statistical power, and the confidence intervals for several non-significant results were wide, so those results are inconclusive. Future studies should aim to replicate these findings using larger samples with balanced representation of males and females in order to enhance statistical power and improve the generalizability of the results.

Second, in the present study noise exposure was treated as a continuous variable and quantified using an annual noise exposure questionnaire. This approach differs from that used in several previous studies, which categorized participants into discrete exposure groups (e.g., low- and high-noise) and estimated exposure using lifetime noise exposure questionnaires (Bramhall et al., 2017; Liberman et al., 2016). Some earlier investigations have also employed the questionnaire used in the current study (Bhatt et al., 2022; Suresh and Krishnan, 2020; Washnik et al., 2023, 2020); however, this instrument does not include a comprehensive range of potential noise exposure sources and does not account for exposures occurring beyond the preceding year. While lifetime noise exposure questionnaires may provide a broader estimate of cumulative exposure, they are also subject to limitations because they rely on retrospective recall of past events and are therefore susceptible to memory bias. Given that the effects of noise exposure are cumulative, exposure estimates may be more reliable if questionnaire-based measures are complemented with objective noise dosimetry. Accordingly, future studies investigating NIHHL in humans would benefit from integrating lifetime noise exposure questionnaires with direct noise dosimetry measurements as conducted in a recent study (Skoe et al., 2019).

Another limitation of the present study is the absence of measures assessing working memory or non-verbal intelligence. Previous research has demonstrated that greater working memory capacity is associated with enhanced speech-in-noise performance (Escobar et al., 2020; Gordon-Salant and Cole, 2016; Parbery-Clark et al., 2009). Consequently, the negative effect of noise exposure on CNC test performance observed in this study cannot be attributed solely to annual noise exposure, as potential contributions from cognitive factors such as working memory or non-verbal IQ cannot be ruled out.

We also did not record other proposed measures of cochlear synaptopathy, such as the wave I/wave V amplitude ratio, the summating potential to action potential ratio, wave V latency in noise, or the middle ear muscle reflex, so we cannot say how the stacked ABR compares with them. Future studies should record these measures in the same participants. Furthermore, ABRs were recorded from the left ear only, whereas the cochlear covariates were averaged across ears. The cochlear measures were adjusted for as covariates, which is not a formal mediation test, and subclinical outer hair cell dysfunction that these measures cannot detect cannot be excluded.

Although the findings suggest that stacked ABR wave I amplitude has potential as a measure of subtle physiological deficits associated with NICS, its clinical feasibility should also be considered. Recording the frequency-specific ABR waveforms and deriving the stacked ABR waveform took approximately 60–70 minutes, which may be too time-consuming for routine clinical use.

Finally, the participants included in this study were exclusively of European ethnicity. As a result, the findings should be interpreted cautiously and should not be generalized to populations with different ethnic backgrounds. Future research should aim to include participants from diverse ethnic groups and larger samples to enhance the external validity and broader applicability of the results.

### 4.5. Conclusion

Stacked ABR wave I amplitude may be a more sensitive candidate measure of noise-related differences in wave I amplitude than click ABR wave I amplitude, although this requires replication. Neither stacked nor click ABR wave I amplitude was significantly associated with word or sentence recognition in noise**, and these results are inconclusive**. Higher NEB was associated with poorer word recognition in noise on the CNC test, whereas its association with AzBio sentence recognition was not significant. Together, these findings suggest that higher noise exposure is associated with smaller stacked ABR wave I amplitude and, separately, with poorer word recognition in noise in young adults with clinically normal hearing.

## Data Availability

All data produced in the present study are available upon reasonable request to the authors

