## Appendix A for "Stacked ABR Wave I Amplitude and Speech-in-Noise Performance in Relation to Noise Exposure in Young Adults with Normal Hearing"

**Table A1. Linear mixed-effects model of iChirp wave I amplitude (mastoid and tiptrode; n = 34)**

| **Predictor** | **β** | **SE** | **p** |
| --- | --- | --- | --- |
| NEB | −.161 | .093 | .084 |
| Sex (female) | .184 | .196 | .348 |
| Notch condition (vs 8 kHz): No notch | −.951 | .142 | < .001 |
| 0.5 kHz | −.716 | .142 | < .001 |
| 1 kHz | −.661 | .142 | < .001 |
| 2 kHz | −.457 | .142 | .001 |
| 4 kHz | −.422 | .142 | .003 |

*Random intercept for participant. Amplitudes were z-scored within electrode, and electrode was included as a fixed effect (its coefficient is zero by construction). NEB was standardized. NEB effect, likelihood-ratio test: χ²(1) = 3.13, p = .077. NEB × electrode: χ²(1) = 0.14, p = .705. NEB × condition: χ²(5) = 14.95, p = .011.*

**Table A2. Linear mixed-effects model of iChirp wave I latency (mastoid and tiptrode; n = 34,**

| **Predictor** | **B (ms)** | **SE** | **p** |
| --- | --- | --- | --- |
| NEB (per SD) | −.073 | .049 | .136 |
| Sex (female) | −.073 | .103 | .482 |
| Electrode (mastoid vs tiptrode) | −.094 | .025 | < .001 |
| Notch condition (vs 8 kHz): No notch | −.430 | .043 | < .001 |
| 0.5 kHz | .121 | .043 | .005 |
| 1 kHz | .185 | .043 | < .001 |
| 2 kHz | .112 | .043 | .009 |
| 4 kHz | .030 | .043 | .480 |

*Random intercept for participant. Wave I latency in ms. NEB was standardized (1 SD = 5.91 dB). NEB effect, likelihood-ratio test: χ²(1) = 2.35, p = .125. NEB × electrode: χ²(1) = 0.02, p = .885. NEB × condition: χ²(5) = 4.29, p = .508.*
