## Appendix B for "Stacked ABR Wave I Amplitude and Speech-in-Noise Performance in Relation to Noise Exposure in Young Adults with Normal Hearing"

**Table B1.** Sources of annual noise exposure (n = 34). Values are the number (%) of participants reporting each activity and its share of the total dose (percentage of the annual exposure limit; Johnson et al., 2017). Firearm noise is not included.

| **Source** | **Participants reporting** | **Share of total dose** |
| --- | --- | --- |
| Musical instrument | 13 (38%) | ~20% |
| Motorized vehicles | 9 (26%) | ~24% |
| Heavy equipment | 12 (35%) | ~20% |
| Commercial sporting events | 23 (68%) | ~17% |
| Power tools | 16 (47%) | ~6% |
| Music via speakers | 34 (100%) | ~5% |
| Music via earphones | 32 (94%) | ~4% |
| Occupational noise | 4 (12%) | ~2% |
| Small aircraft | 2 (6%) | <0.1% |
